# Community and stakeholder perspectives on the socio-ecological factors shaping cholera prevention and control in Zambia: A qualitative study

**DOI:** 10.64898/2026.12.01.26369361

**Authors:** Josphat Bwembya, Mosoka Fallah, Cathy Asiimwe Tabaro, Oluwatoyosi Olawande, Abigael Abiy Mesfin, Moses Bamutura, Shahd Osman Sayed Osman, Kelvin Mwangilwa, Moses Banda, Mutola Sianga, Constance Simooya, Joseph M Zulu, Tamrat Shaweno, Placide Mbala Kingebeni, Doreen Mainza Shempela

**Affiliations:** Zambia National Public Health Institute, Lusaka, Zambia; Africa Centres for Disease Control and Prevention, Addis Ababa, Ethiopia; University of Zambia, School of Public Health, Lusaka, Zambia; Ministry of Health, Lusaka, Zambia

## Abstract

Cholera remains a recurrent public health threat in Zambia, yet little qualitative evidence integrates community and stakeholder perspectives on the factors shaping its prevention and control. We explored perceptions, beliefs, and practices related to cholera transmission, prevention, and care-seeking. Between 30 April and 18 May 2026, we conducted a qualitative descriptive study in urban Lusaka and rural Monze District, comprising six focus group discussions, six in-depth interviews, and twelve key informant interviews (56 participants: community members, cholera survivors and caregivers, community and traditional leaders, health workers, and public health and humanitarian officials; 16 encounters in Lusaka and 8 in Monze). Encounters were held mainly in Nyanja or Tonga, audio-recorded, transcribed verbatim and translated into English. Reflexive thematic analysis, guided by the Socio-Ecological Framework, was conducted in NVivo by three researchers, who coded one-third of transcripts collaboratively; sample adequacy was judged by information power rather than saturation. The analysis yielded six themes: making sense of cholera; responding to illness; a disease of place; living with cholera; preventing cholera; and the role of the system. Most participants were aware of the main signs and transmission routes of cholera, but risk was often not believed until illness was experienced, and home, traditional, or religious remedies frequently preceded delayed facility care. Cholera was framed as a disease of place, driven by unsafe water, poor sanitation, waste, flooding, crowding, and population mobility, yet affected households faced moralised blame and stigma. Wealthier households were described as reaching care faster because they could afford transport. In Lusaka, stigma tied to the equation of cholera with dirt was described as ongoing; in Monze, contagion-related stigma was described as having receded after sensitisation, and absent latrines and travel-linked cases featured. Cost and access barriers constrained willingness to adopt preventive practices. The oral cholera vaccine was perceived as widely accepted. Refusal was attributed to religious beliefs, rumours, low perceived risk, the vaccine’s taste and fatigue with repeated vaccination campaigns. Sustained, local-language sensitisation through trusted interpersonal channels was valued. By comparing urban and rural settings across socio-ecological levels during an active outbreak, this study extends earlier Zambian qualitative work focused on single interventions. Cholera control in Zambia depends on trust, structural conditions, and equity, not knowledge alone. It requires sustained community engagement alongside investment in water, sanitation and hygiene and equitable access to prevention commodities and care.

## 1. Introduction

Cholera remains a significant public health threat in Sub-Saharan Africa, closely linked to inadequate access to clean water, poor sanitation, and weak health systems [1]. Multiple African countries, especially those affected by conflict, displacement, and fragile infrastructure, continue to report large-scale, recurrent outbreaks [2,3], even as international efforts pursue the Global Task Force on Cholera Control’s 2030 elimination target [2]. In December 2025, the World Health Organization (WHO) African Region reported 8,062 new cholera cases across ten countries, with the Democratic Republic of the Congo, Mozambique, and Burundi accounting for the largest numbers that month [4].

Zambia exemplifies this persistent challenge. Outbreaks occur almost every rainy season, and in some areas the incidence is high throughout the year, mainly driven by inadequate water and sanitation, overcrowding, weak waste management, flooding, population mobility, especially through porous borders with high-risk countries where cholera is endemic, and gaps in Risk Communication and Community Engagement (RCCE) [5–7]. Between 1977 and 2018, Zambia reported 29 outbreaks, with case fatality rates ranging from approximately 0.5% to 9.3% [7]. The largest outbreak, spanning October 2023 to June 2024, caused 23,277 cases and 740 deaths nationally, translating into a case fatality rate of 3.2% that exceeded the WHO-recommended threshold of under 1% [8]. Lusaka Province alone accounted for 76% of cases and 77% of deaths [8]. A further outbreak, first detected on 5 August 2025 [9], remained active into the fieldwork period for this study, with 223 cases and 2 deaths reported nationally in the 28 days to 26 April 2026 [10].

Cholera control cannot rely on clinical care and emergency response alone. It also requires early detection, investment in water, sanitation and hygiene (WASH), oral cholera vaccination where indicated, and strong community engagement to improve knowledge and support the adoption of protective behaviours, so that communities understand transmission, care-seeking, and feasible preventive actions [5]. Zambia has a growing epidemiological and programmatic evidence base documenting the scale, distribution, and institutional response to its recurrent outbreaks [6–8]. However, comparatively little published qualitative evidence integrates community and multi-stakeholder perspectives, such as those of health workers, traditional leaders, and public health officials, within a single analytic frame. A recent scoping review of the evidence on which Zambia’s cholera elimination roadmap is grounded identified a paucity of peer-reviewed literature on community engagement in cholera control, noted that the social implications for affected communities have not been deeply studied, and called for research to inform decentralised, community-centred interventions [11]. Treating community and health-system factors as separate lines of inquiry offers little insight into how these levels interact, risking interventions that fail to resonate with affected populations.

This study addresses this gap using the Socio-Ecological Framework (SEF), which holds that interacting individual, interpersonal, community, institutional, and policy-level factors shape health behaviours [12,13] and helps identify intervention points across these levels [14]. Individual-level constructs from the Health Belief Model, particularly perceived susceptibility and self-efficacy, were used as a secondary, sensitising lens to inform the interview guides and the interpretation of individual-level findings [15,16]. The study draws on the perspectives of community members, cholera survivors and caregivers, community and traditional leaders, health workers, and public health and humanitarian officials in two settings with contrasting population density, water and sanitation infrastructure, and cholera exposure: urban, high-density Lusaka and rural Monze District. Earlier Zambian qualitative work examined single interventions in one setting, such as oral cholera vaccine uptake in Lusaka compounds [17]; this study instead compares an urban and a rural setting across socio-ecological levels during an active outbreak. In doing so, it responds to the gap identified by Mbewe et al. [11], generating Zambia-specific, multi-stakeholder qualitative evidence to inform risk communication, community engagement, and cholera control strategies in Zambia and comparable settings.

### 1.1. Aim and objectives

This study aimed to explore community and stakeholder perceptions, beliefs, and practices related to cholera transmission, prevention, and care-seeking in Zambia, and the multi-level factors shaping them. Specifically, it sought to: (1) describe community and stakeholder knowledge, perceptions, and risk beliefs regarding cholera transmission; (2) document prevention and care-seeking practices and the barriers and enablers shaping them, including stigma, social dynamics, and communication channels; (3) examine differential vulnerability and equity considerations across population groups and study settings; and (4) elicit stakeholder recommendations for strengthening cholera prevention, control, and response.

## 2. Materials and methods

### 2.1. Study design

This study adopted a qualitative descriptive design to provide a comprehensive, contextually grounded description of participants’ accounts while remaining compatible with a range of analytic techniques [18,19]. It was led by the Zambia National Public Health Institute (ZNPHI) in collaboration with the Zambia Ministry of Health, with support from the Africa Centres for Disease Control and Prevention (Africa CDC) and the University of Zambia. The study was nested within a broader multi-country investigation of the socio-ecological and behavioural drivers of cholera prevention and control in Zambia and Burundi. This paper reports the Zambia qualitative strand only. Within this descriptive frame, Braun and Clarke’s reflexive thematic analysis [20,21] was used to develop the interpretive themes reported in Section 3, adopting a contextualist, interpretivist orientation that treated coding and theme development as an active, researcher-driven process considering both semantic and latent meaning. The study is reported in accordance with the Consolidated Criteria for Reporting Qualitative Research (COREQ) checklist (S1 Checklist).

### 2.2. Study setting

Data collection took place in two settings with contrasting epidemiological and environmental profiles: Lusaka District, an urban, high-density setting with a documented history of large, recurrent outbreaks and the highest recent case and death burden nationally [6–8], and Monze District, a rural district in Southern Province with lower population density and a different water and sanitation infrastructure profile, selected as a contrasting rural comparator consistent with the study’s multi-country protocol. Within Lusaka, data were collected across several high-density compounds, including Chawama, Kalingalinga, Kanyama, and Mtendere. In Monze, data were collected in Manungu Market area, Siatontola, and rural Monze more broadly.

### 2.3. Researcher characteristics and reflexivity

Data were collected by a team of six experienced qualitative researchers (one male, five female) working on behalf of ZNPHI (Section 2.1). At the start of each encounter, data collection team members introduced themselves and the study’s institutional backing. They explained the study’s purpose of informing risk communication, community engagement, and outbreak preparedness and response across Africa CDC member states, and worked in participants’ preferred local language where required (Section 2.5). The team approached the study as an outbreak-response investigation intended to inform ongoing risk communication and community engagement efforts. This positioning shaped the interview guides’ emphasis on actionable recommendations. The interviewers held bachelor’s or master’s degrees in public health or the social sciences, and were contracted research assistants. They received three days of training on the study protocol, interview guides, consent procedures and research ethics before fieldwork. Fieldwork was coordinated by authors J.B., K.M., M.Ba. and C.S. None of the interviewers had a prior relationship with research participants.

### 2.4. Sampling and participants

Participants were purposively sampled to capture diverse perspectives across the socio-ecological levels of interest. They included community members and households affected by cholera i.e., cholera survivors and caregivers, community and traditional leaders, health workers, and government and humanitarian agency officials. Eligible community participants were permanent residents of the study area, to ensure sustained, first-hand knowledge of the local context. Community members and focus group participants were identified with the assistance of community health workers, who invited them in person. Cholera survivors were identified from health facility admission registers with the assistance of health workers and subsequently traced with the assistance of community health workers. Key informants held relevant institutional roles or experience. They were approached directly in their institutional roles, in person or by telephone.

The number and distribution of qualitative encounters (not the number of individual participants within each encounter) were fixed a priori under the standardised protocol of the broader multi-country Africa CDC investigation (Section 2.1), for comparability with the parallel Burundi arm: six focus group discussions (FGDs), six in-depth interviews (IDIs), and twelve key informant interviews (KIIs), allocated purposively across the five respondent categories and two study sites (Table 1). All 24 encounters were fielded, yielding 56 individual participants (Table 1). Two key informants who were unavailable, and one cholera survivor in Monze who declined to participate, were replaced with individuals meeting the same eligibility criteria.

**Table 1.** Characteristics of qualitative data collection encounters.

| **Data collection method** | **No. of encounters** | **Individual participants** | **Respondent categories** | **District(s)** | **Gender composition (participants)** |
|---|---|---|---|---|---|
| Focus group discussions (FGDs) | 6 | 38 | Community members, parents/community members | Lusaka (4), Monze (2) | Mixed (2 FGDs: 3F/3M each), Women only (1: 8F), Men only (1: 6M), Not recorded (2 FGDs: 6 participants each) |
| In-depth interviews (IDIs) | 6 | 6 | Cholera survivors (2), caregivers (3), contact of patients (1) | Lusaka (4), Monze (2) | Female (1), Male (1), Not recorded (4) |
| Key informant interviews (KIIs) | 12 | 12 | NGO officers, humanitarian experts, disaster management officials, clinicians, community/traditional leaders, district health officials, WASH advisor | Lusaka (8), Monze (4) | Female (2), Male (4), Not recorded (6) |
| Total | 24 | 56 |  |  |  |

FGD, focus group discussion; IDI, in-depth interview; KII, key informant interview; NGO, non-governmental organisation; WASH, water, sanitation and hygiene; F, female; M, male.

Fixing the number of encounters a priori, rather than following saturation-based stopping rules, is defensible where the sampling frame, categories, and objectives are clearly specified in advance [22], particularly in multi-sited, comparative research [23]. Given this sample deliberately combines three data collection methods and five respondent categories across two sites, its adequacy is better assessed through Malterud et al.’s concept of information power [24] than through saturation ranges derived from more homogeneous samples [25].

### 2.5. Data collection

Fieldwork was conducted between 30 April and 18 May 2026, during the active phase of the cholera outbreak first detected in Zambia on 5 August 2025 (Section 1). Interviews and FGDs took place in health facilities (including Chawama Level One Hospital, Kalingalinga Health Centre, Mtendere Clinic, and Siatontola Health Facility), community and market settings (including Manungu Market), and key informants’ own offices.

Semi-structured IDI, KII, and FGD guides were developed in English, informed by the SEF, and pretested prior to fieldwork. They covered community knowledge on cholera, perceived transmission routes, stigma, attitudes towards prevention (including the oral cholera vaccine), treatment-seeking behaviour, exposure and risk behaviours, and policy- and system-level preparedness and recommendations. Interviews and discussions were conducted in private settings and lasted approximately 20-120 minutes depending on respondent category. All 24 encounters were audio-recorded, with separate verbal consent for recording in addition to the written or thumbprint-signed consent described in Section 2.8. Each encounter was led by one facilitator, with a second team member taking notes in some encounters. Field notes were recorded during or immediately after encounters. Apart from the research team and infants accompanying some mothers, only participants were present. No repeat interviews were conducted. Guides were delivered in participants’ preferred language by bilingual interviewers, predominantly Nyanja in Lusaka and Tonga in Monze District, with English used flexibly where participants preferred.

### 2.6. Data management

Audio recordings were downloaded to a secure, access-restricted laptop within 24 hours, then transcribed verbatim and, where necessary, translated into English by the researcher who had conducted the encounter. Potentially identifying details, such as participant names and specific employers, were removed or replaced with generic descriptors during transcription. Participants are referred to below by respondent category (for interviews), study site and a sequential, study-wide data collection ID (for example, FGD 01, IDI 03, KII 09), which is independent of the identifiers used in the underlying field recordings. Data quality was maintained through regular supervision, spot checks, and transcript review. Transcripts were not returned to participants for comment or correction.

### 2.7. Data analysis

Data were analysed using Braun and Clarke’s reflexive thematic analysis [20,21], applied to English language transcripts and managed in NVivo Version 14. Coding combined deductive codes, informed primarily by the SEF and, for individual-level accounts, by Health Belief Model constructs (perceived susceptibility, severity, benefits and barriers, cues to action, and self-efficacy), and inductive codes capturing concepts emerging directly from participants’ accounts. A codebook (S1 Appendix, in which Table B maps codes to themes and subthemes) comprising nine coding domains and 69 codes, structured deductively around the four study objectives, and refined inductively during coding, was used as an organising device for interpretation.

Three members of the analytic team, drawn from public health and social science backgrounds and trained in the codebook and coding procedures beforehand, coded the dataset. Eight of the 24 (33%) transcripts, purposively selected across respondent categories and study sites, were coded collaboratively by two or more coders to bring out diverse readings of the data. Differences in interpretations were discussed with reference to the codebook and the wider dataset and used to refine the developing analysis, rather than to arrive at a single, adjudicated coding. Divergent or contradictory accounts, such as the coexistence of broadly accurate biomedical knowledge with denial and delay (Section 3.1), or contrasting reports of stigma as prominent versus fading (Section 3.3), were retained and are reported alongside majority patterns.

During thematic mapping meetings, codes within each coding domain were compared across respondent categories and study sites and iteratively grouped, using a constant comparison approach, into six themes and 25 initial subthemes. During write-up, subthemes drawing on the same codebook domains and overlapping conceptually were merged, yielding the 17 subthemes reported in Section 3 (Table 2). A version log recording codebook revisions, together with analytic memos documenting coding decisions, was maintained as the study’s audit trail. Findings were presented to national-level stakeholders, some of whom were participants, for feedback.

**Table 2.** Qualitative themes and subthemes.

| **Socio-ecological level** | **Theme** | **Subthemes** |
|---|---|---|
| Individual level | Making sense of cholera: knowledge, risk and competing explanations | Baseline knowledge and recognition; Knowing but not believing (denial and “it won’t reach me”); Competing explanations (blame, the supernatural and mistrust) |
|  | Responding to illness: home first, hospital later | Home first: remedies and delay; Formal care and (dis)trust |
| Environmental and structural level | A disease of place: environmental and structural drivers of transmission | Faecal–oral pathways (water, sanitation, waste, flooding and food); Crowding and the shanty–suburb divide; Population mobility and imported cases |
| Interpersonal and community level | Living with cholera: stigma, shame and uneven vulnerability | Stigma: labelling, concealment and its contested reach; Uneven vulnerability and inequity; Gendered roles and household decision-making |
| Multilevel prevention | Preventing cholera: willing practices, structural limits and the vaccine | Prevention practices: willing but uneven; Cost and access barriers; The vaccine question (oral cholera vaccine acceptance and hesitancy) |
| Institutional and policy level | The role of the system: institutions, communication and recommendations | Sensitisation, channels and trust; Institutional and service gaps and dependency; Recommendations across levels |

### 2.8. Ethical considerations

The study was conducted in accordance with the Declaration of Helsinki and was approved by the ERES Converge Institutional Review Board in Zambia (approved 21 April 2026; reference number 2026-Apr-011). Data collection authorisation was obtained from the Zambia Ministry of Health headquarters and from provincial and district health offices. All participants provided written informed consent, or thumbprint-signed consent where literacy was limited, after the study’s purpose, voluntary nature, and their right to decline individual questions or withdraw were explained. Audio recording was separately consented to verbally, and this was documented by the interviewer. Participants in in-depth interviews and focus group discussions received 50 Zambian kwacha to reimburse their time and transport costs. Key informants, interviewed in their professional capacity, were not reimbursed. Potentially identifying details were removed during transcription. Quotations are attributed only by data collection ID, respondent category and study site.

### 2.9. Use of artificial intelligence tools

During the preparation of this manuscript, the authors used Claude (Anthropic; Opus 5.5) for language editing, condensing the text, checking references and in-text citations, and formatting to the journal template. The tool was not used for study design, data collection, coding, or theme development. The authors reviewed and edited all output and take full responsibility for the content of this publication.

## 3. Results

Six themes, comprising 17 subthemes, were identified across the FGDs, IDIs, and KIIs conducted in urban Lusaka and rural Monze (Table 2). These themes are presented below with illustrative, de-identified quotations, attributed by data-collection ID, respondent category for interviews, and study site; further quotations for each subtheme are provided in S1 Table. Differences by site or respondent group are noted where they arose; because Lusaka contributed twice as many encounters as Monze (Table 1), site contrasts are tentative.

### 3.1. Individual level

#### 3.1.1. Making sense of cholera: knowledge, risk and competing explanations

Community members, survivors, and health-system and civil-society key informants alike described broadly accurate biomedical features of cholera, an understanding that coexisted, particularly among community members, with a persistent gap between knowing and believing and with alternative explanations circulating alongside it.

*Baseline knowledge and recognition.* Cholera was consistently described as an acute, abnormal diarrhoeal illness linked to dirt, unsafe water, and contaminated food. Views of community knowledge differed by respondent group: Monze district health officials described it as having increased after sensitisation, whereas Monze community leaders and a Lusaka WASH advisor considered rural knowledge limited.

*“You can tell that this is not normal diarrhoea, like the usual one… you can tell that this one is too much, I think something is just wrong.” (FGD 01, Lusaka)*

*Knowing but not believing: denial and “it won’t reach me.”* The more striking pattern was the distance between awareness and personal conviction, with the disease often taken seriously only once it was close at hand. Disbelief differed by setting: in Monze, belief followed the first local deaths; in Lusaka, recurrent outbreaks had normalised the illness as “the usual season for diarrhoea and vomiting”. What was missing was perceived susceptibility, not knowledge.

*“We never used to believe that cholera is real, but when we experience it in our village that is the moment [you] realize that cholera is real and it kills.” (FGD 06, Monze)*

*Competing explanations: blame, the supernatural and mistrust.* Cholera was widely viewed as a disease of dirt, and by extension, of careless or unclean households. This othering fed directly into stigma.

*“Unfortunately, people think that cholera is due to being dirty. So that brings up the stigma part of it… the general consensus is cholera is equal to filth.” (KII 08, district health official, Lusaka)*

Alongside the biomedical account, competing explanations existed. These included symptoms mistaken for poisoning and, less often, spiritual or conspiracy beliefs, which could delay recognition of illness. Some Lusaka participants reported claims that the outbreak was fabricated through “fake statistics”. Explaining cholera through dirt was common to both settings, but its moralised form, labelling affected households as dirty, was voiced mainly in Lusaka, whereas spiritual explanations arose in both settings and, in Monze, were attached to the first unexplained cases.

*“We were thinking it’s witchcraft. I am one of those first people whose household had cholera. At first we just thought it was witchcraft and the child ended up dying.” (FGD 06, Monze)*

#### 3.1.2. Responding to illness: home first, hospital later

*Home first: remedies and delay.* The initial response was typically self-management at home, including oral rehydration, herbal remedies, or prayer, before any thought of a facility.

*“The first option is the home management, which is more associated with traditional [remedies]… only when it gets worse do they remember to go to the clinic actually.” (KII 01, NGO officer, Lusaka)*

Delay in reaching care was described repeatedly across respondent categories, attributed to minimisation of early symptoms and to practical obstacles, including fear of the cholera treatment centre itself. A Lusaka key informant described a cycle in which late arrival led to deaths that were blamed on the clinic, further lowering trust in it as a first option. In Monze, a ward councillor attributed delay to unrecognised symptoms rather than stigma. In both settings, fear that the cholera centre meant isolation, infection or death led some to consult pastors or traditional healers first, and Monze health officials had begun engaging traditional healers to refer patients.

*“That is the biggest fear I had… that was my biggest fear, what if I don’t have cholera and then they take me to the cholera center. So I told myself that I shouldn’t rush myself to the hospital.” (IDI 05, survivor, Monze)*

*Formal care and (dis)trust.* Once formal care was reached, it was generally valued, and positive experiences reinforced trust in the health system. A Lusaka survivor described households now reaching the clinic quickly, even at night.

*“Yes, we trust it because just as you came here, we are learning, so for us finding a solution is to go to the clinic. The clinic helps, yes you can use the herbs, but you need to go to the clinic to find the best solution.” (FGD 03, Lusaka)*

This trust was not, however, universal. Long queues were described as demoralising, and one participant offered a divergent account contrasting the treatment of poorer and wealthier patients at the point of care:

*“OK If a poor man is sick and a rich man is sick, those who are rich, the doctors are going toattend[ing] to them first compared to you, even if you reached there first. So, the person who is rich will be attended to first than who is poor.” (FGD 02, Lusaka)*

### 3.2. Environmental and structural level

#### 3.2.1. A disease of place: environmental and structural drivers of transmission

Participants located cholera’s origins overwhelmingly in the shared physical environment rather than individual conduct, framing the disease as a condition of place.

*Faecal–oral pathways: water, sanitation, waste, flooding and food.* Unsafe water and open or shared toilets were named repeatedly across FGDs, IDIs, and KIIs, spanning both study sites, often connected through everyday vectors such as flies and contaminated food. The emphasis differed by setting. In Lusaka, concern centred on intermittently unsafe tap water and on refuse washed into shallow wells; in Monze, on open defecation, with stool carried into water sources by rain. Both described one chain from failing infrastructure to contaminated food and hands.

*“If you are using a toilet that is open, there are flies that stay in that unclean or dirty toilet and those flies leave the toilet and come to the place where… you are eating.” (FGD 02, Lusaka)*

*“Most people in this community do not have toilets. You can even count the ones who have. Majority of them just going to the bush.” (FGD 06, Monze)*

*Crowding and the shanty-suburb divide.* Density and unplanned settlement were perceived to amplify transmission, with explicit contrasts drawn between compounds and better-serviced areas. Lusaka key informants saw crowded compounds as more vulnerable than rural areas, yet Monze participants also described closely built houses and shared toilets, suggesting that density, not an urban–rural label, defined risk.

*“When you look at the area, there is no proper house planning; the structures are built anyhow. When you go there, you will see there are no roads, and even an ambulance cannot pick someone who is sick. The other problem is that the place is overcrowded such that even when one neighbor gets sick, the other household is likely to get the infection.” (KII 07, community leader, Monze)*

*Population mobility and imported cases.* Beyond the immediate physical environment, key informants and one survivor linked the introduction and spread of cases to population movement across district and provincial lines. These accounts came almost entirely from Monze, where index cases were traced to train passengers and fish traders, placing the rural district within a wider transmission network.

*“So I may not be able to give a conclusive answer in that I was not in Monze in 2022… But our first case in 2025 came as a result of it was a travelled case. They started out as travelled cases.” (KII 12, district health official, Monze)*

### 3.3. Interpersonal and community level

#### 3.3.1. Living with cholera: stigma, shame and uneven vulnerability

Beyond its biological course, cholera carried a heavy social charge, its burden falling unevenly across the community.

*Stigma: labelling, concealment and its contested reach.* Because cholera was equated with dirt, those affected were readily labelled as dirty, regardless of how they got infected.

Labelling translated into shame and concealment, which discouraged disclosure and care-seeking.

*“Stigma is there. There is a feeling that people will laugh at me after I get discharged, saying, ‘He was found with cholera; his house must be dirty. He is not taking good care of his food.’ So stigma is real, and that is why a lot of people feel shy.” (FGD 03, Lusaka)*

*A* clear counter-narrative, however, held that stigma was limited or had receded, with prompt treatment-seeking becoming normal in some communities. The divergence followed setting and time. In Lusaka, stigma was described as current and tied to the equation of cholera with dirt. In Monze, community members described supportive neighbours, but key informants recalled marked, contagion-based stigma in earlier outbreaks, including shunned patients and relatives excluded from burials, which district health officials said had declined after sensitisation and efforts to reintegrate discharged patients.

*“The outbreak for 2023-2024, there was quite an amount of stigma, especially self-stigma. And it led us to have three or four deaths. So when we did a verbal autopsy in those communities, those people felt embarrassed… So in the last outbreak, we didn’t have a lot of stories of stigma.” (KII 11, district health official, Monze)*

*Uneven vulnerability and inequity.* Participants consistently identified those most exposed and least able to cope, including children, the elderly, and the poor. In both settings, inequity lay not in knowledge but in the means to act: wealthier households could pay for transport to the clinic and for oral rehydration salts, chlorine or fuel.

*“Someone from the shanties is sick and someone from the suburbs is sick, you will find that that person from the suburbs is taken faster to the clinic. Why? Because transport is available!” (FGD 02, Lusaka)*

*Gendered roles and household decision-making.* A small number of participants described cholera-related caregiving, hygiene, and treatment-seeking as organised around gendered household roles, with women positioned as both the primary agents of household prevention and the ones responsible for recognising illness and initiating care.

*“Women usually take cholera prevention more seriously because they are mostly responsible for cleaning homes, preparing food, boiling water, and taking care of children. So when there is a cholera outbreak, women are often the ones reminding family members about hygiene.” (FGD 04, Monze)*

By contrast, one key informant described a countervailing belief reported among men that undercut, rather than supported, protective behaviour:

*“Social factors. So one of the things that we realised when we went into the communities is our gentlemen believe that the junta [type of alcohol] is what… the more they drink the junta, they will not get cholera.” (KII 08, district health official, Lusaka)*

Household decision-making around illness could also delay or authorise care-seeking, depending on how symptoms were initially interpreted by senior household members, and some women needed their husbands’ agreement before taking a sick child to the clinic.

Women thus carried much of the labour of prevention, while men often held authority over care-seeking.

These household dynamics rest on relatively few coded excerpts and are reported as illustrative, rather than representative (Section 4.1).

### 3.4. Multilevel prevention

#### 3.4.1. Preventing cholera: willing practices, structural limits and the vaccine

Participants were largely willing to take preventive action, but their efforts repeatedly met structural limits, and attitudes towards the vaccine were similarly mixed.

*Prevention practices: willing but uneven.* Described practices centred on personal and domestic hygiene, safe food, and water treatment. Receptiveness and non-compliance coexisted, and practice tracked perceived threat: Monze participants boiled all drinking water during the outbreak but only intermittently afterwards, consistent with the Health Belief Model’s cues to action, and some Lusaka households boiled rather than chlorinated because chlorine was unaffordable.

*“Here in our community we welcome it with both hands especially that time when we had ORS points, people feel stomach pains they used to rush to the ORS points and drink them. They were so happy…” (IDI 04, contact of patients, Lusaka) “Here in our community, we collect water from the tap, bring it into the house, and start drinking it. We do not even boil it. Boiling is seen as wasting time.” (FGD 03, Lusaka)*

*Cost and access barriers.* Willingness to comply was bounded by cost, supply, and the conduct of services. Chlorine cost was raised in both settings; in Monze, it was said to be rarely free at facilities any longer, and in Lusaka, distribution was perceived as bypassing some areas.

*“Others would say chlorine is expensive and when it comes to boiling, they’ll still say we need to buy charcoal and not everyone who has stoves and who lives in electrified homes. So, they’ll say that it is hard to find charcoal because we are economising.” (FGD 02, Lusaka)*

*The vaccine question: oral cholera vaccine acceptance and hesitancy.* Most participants who discussed the oral cholera vaccine described it as accepted in their community, though a minority described refusal. These are perceptions of acceptance, not measured uptake.

Acceptance reflected fear of cholera, seen by one participant as more feared than HIV, while refusal was attributed to religious beliefs, rumours, low perceived risk, the vaccine’s taste and, in both settings, fatigue with repeated vaccination campaigns. Access also mattered: campaigns targeted hotspots, a Monze headman reported that few in his community had been vaccinated, and a Lusaka key informant described community questions about restricted eligibility.

*“A lot of people are drinking it [accepted it] because a number of people say it’s better I drink than going to the hospital.” (FGD 03, Lusaka)*

*“We still had a number of refusal cases due to different reasons, personal convictions, religious issues, myths and misconceptions, people thinking this is the mark of the beast… especially the elderly, they were just generally just tired.” (KII 12, district health official, Monze)*

### 3.5. Institutional and policy level

#### 3.5.1. The role of the system: institutions, communication and recommendations

Participants located much of the responsibility for cholera control with the wider system, framing most of their recommendations accordingly.

*Sensitisation, channels and trust.* Health education and sensitisation were the most frequently cited enablers, and their withdrawal was felt as a loss. Views differed by group: Monze community members described effective ongoing teaching, whereas a Monze ward councillor said health technicians stayed in their offices and volunteers worked only for allowances; complaints of withdrawn visits came from Lusaka. Some community members suspected sensitisers of seeking money, although a Lusaka health official saw incentives as enabling volunteer outreach. Door-to-door visits in local languages were preferred over megaphones and television, and information consistent across radio and the health facility was trusted. Sensitisation was valued less for new information than for sustained, trusted contact.

*“If they could do what they used to do some time back, going around teaching us about hygiene. But since they stopped, people have forgotten about the disease.” (FGD 03, Lusaka)*

*Institutional and service gaps and dependency.* The strongest systemic concern was the erosion of basic services, often voiced as longing for a more functional past. Responsibility was contested within Lusaka: most blamed irregular council collection and unplanned settlements, whereas one focus group described a “dependency syndrome”, mirroring the tension between structural explanation and individual blame.

*“In the past, it used to be better; they never used to dump garbage anyhow… the city council would come and clean up the drainages and collect garbage for disposal.” (FGD 02, Lusaka)*

*Recommendations across levels.* Participants’ recommendations clustered at the structural and community levels. Community members asked for concrete provisions, such as piped water with latrines, chlorine and regular sensitisation, whereas key informants proposed mechanisms such as survivor champions and settlement planning.

*“When they make toilets, they should also provide water supply. Not where do you make a toilet without water? We want to have a toilet and a pipe of water.” (FGD 03, Lusaka)*

*“So we started using survivors for, like those door-to-door messaging; the cholera survivors would also be involved to talk to their community through their networks.” (KII 09, humanitarian expert, Lusaka)*

## 4. Discussion

Cholera prevention and control in the study settings was shaped by interactions across all SEF levels, from individual beliefs to institutional service delivery.

At the individual level, participants generally described accurate biomedical knowledge of cholera, consistent with prior evidence that awareness is often high even where preventive behaviour lags [26]. A comparable knowledge-practice gap was recently documented in coastal Ghana, where high awareness of cholera coexisted with poor preventive practice [27]. This study found a persistent version of that gap: participants described cholera as being taken seriously only once illness or death came close to home, aligning with the Health Belief Model’s emphasis on perceived susceptibility as a driver of protective behaviour distinct from knowledge itself [15,16]. Competing explanatory models, including moralised blame and, less commonly, spiritual or conspiracy beliefs, are consistent with evidence from other African cholera-endemic settings, where locally embedded explanations such as witchcraft remained widespread, especially in rural areas, alongside biomedical understanding [28]. At the community and environmental levels, participants overwhelmingly framed cholera as a disease of place, a product of unsafe water, poor sanitation, uncollected waste, flooding, and crowding rather than individual failing, even as the same participants invoked individual blame when discussing stigma. We suggest this tension between structural causation as explanation and individual blame as social response is the most conceptually significant pattern in these data. A qualitative study in Goma, Democratic Republic of the Congo, similarly found that residents chiefly attributed cholera to inadequate water infrastructure and poverty, while also describing discriminatory responses, such as motorcycle-taxi drivers refusing to transport suspected patients [29], suggesting the pattern may not be specific to Zambia. In Monze, a district health official linked self-stigma to three or four deaths in the 2023–2024 outbreak, showing that stigma can be fatal as well as distressing. The tension may reflect two social functions operating side by side: an explanatory account of transmission, and a moralised account of individual worth that governs how communities respond to those already affected. The contrast participants drew between shanty compounds and better-serviced suburbs reinforces evidence that recent outbreaks have concentrated in dense, under-serviced urban districts [8].

Population mobility emerged as an additional, less proximate driver, reported almost only in Monze and mainly by key informants rather than community members, who linked rapid spread to travel-related index cases and transport corridors, consistent with regional evidence of cross-border transmission, for example between Mozambique and Malawi [30]. Because mobility-linked introduction operates largely outside individual behavioural control, it points to surveillance and cross-boundary coordination needs. Targeted messaging at transport hubs and along inter-provincial routes should complement, not substitute for, household- and community-level WASH and sensitisation interventions.

The data also highlighted household-level dynamics not typically featured in prior Zambian cholera research, though only a small number of participants reported them. Women were positioned as the primary agents of household hygiene and prevention and often the first to recognise symptoms, though care-seeking decisions could depend on how senior household members, including husbands, interpreted them. This finding is consistent with evidence from Mozambique, where women’s caretaking role increases their exposure and decisions to seek care are often made jointly with spouses or other relatives rather than by a single individual [30]. RCCE and household-level interventions in Zambia may therefore be more effective if they explicitly engage male decision-makers rather than directing hygiene messaging solely at women. As noted in Section 4.1, these observations should be treated as indicative.

At the health-system level, participants frequently described home, traditional, or religious remedies as preceding formal care, and a specific fear of the treatment centre itself acted as a deterrent for some. These are concrete, addressable delay points distinct from a lack of awareness. Qualitative evidence from cholera hotspots in the Democratic Republic of the Congo similarly highlights the role of traditional health practitioners and drug shops in diarrhoea management, and the influence of caregiver demands shaped by cultural beliefs on treatment choice [31]. Once reached, however, formal care was generally described positively, suggesting the primary barrier is not distrust of treatment but the threshold for deciding to seek it. This trust nonetheless coexisted with one participant’s account of a perceived socioeconomic gradient in promptness of care. While resting on a single quotation, this finding points to a possible perceived equity gap that, if substantiated, could deter poorer households from timely care-seeking, consistent with the SEF’s emphasis on structural factors operating independently of individual belief [12,13].

At the institutional and policy levels, participants placed considerable weight on sensitisation, valuing it where present and its withdrawal as a loss, and preferred direct, local-language, interpersonal communication over generic messaging. Cost and access barriers to chlorine and other commodities, and uneven distribution between communities, point to gaps in the last mile of prevention programming. Most participants who discussed the oral cholera vaccine described it as accepted in their community. This reflects perceived acceptance, not coverage: a 2024 survey in Kanyama, Lusaka, found that only 18% of adults reported receiving at least one dose and fewer than 10% of the unvaccinated would accept it [32]. The minority who described refusal cited personal conviction, religious belief, rumours, low perceived risk, and fatigue with repeated campaigns, particularly among the elderly, reasons each requiring a tailored response. Rumours and incomplete information similarly shaped vaccine decisions in earlier work in Lusaka compounds [17]. Geographically targeted campaigns, which left some communities unvaccinated and prompted questions about eligibility, also call for clear communication about who is offered the vaccine and why.

These findings resonate with recent implementation evidence. Zambia’s Integrated Community Strategy for Cholera Control in Copperbelt Province combined WASH commodities, community-based volunteers, and door-to-door sensitisation, and was associated with a marked reduction in cases and deaths [8], illustrating the same sensitisation- and trust-dependent pathway identified here. By contrast, a mixed-methods evaluation in Ethiopia’s Oromia region found that only 53% of surveyed households had received cholera-related information and that 73% of respondents rated RCCE implementation as poor, with qualitative findings pointing to inconsistent messaging, limited local language materials, and weak feedback mechanisms [33], the same channel, language, and trust barriers identified in Lusaka and Monze. Together, these findings suggest that sensitisation’s effectiveness depends less on whether messaging occurs than on whether it is sustained, trusted, delivered in local languages, and responsive to community feedback [30].

This emphasis on sensitisation should not be read as evidence of a knowledge deficit to be corrected. Many participants across all three data sources already described broadly accurate biomedical knowledge. The barriers identified above (cost, access, institutional service gaps, socio-economic differences in the speed of reaching care described in both settings, and a perceived equity gap at the point of care raised by one participant) were structural and relational rather than cognitive. Effective interventions should therefore address trust, affordability, and system responsiveness rather than simply deliver more health education.

Although tentative, the contrasts between settings suggest that the same socio-ecological levels operated differently. In Lusaka, recurrent outbreaks had normalised the disease and dirt-based stigma persisted; in Monze, first local deaths, absent latrines and travel-linked introduction dominated, and contagion-based stigma was described as having receded after sensitisation and reintegration efforts. Urban risk communication may therefore need to address normalisation and stigma, and rural efforts early recognition, sanitation and surveillance along transport routes.

### 4.1. Strengths and limitations

This study’s principal strength is its multi-level design. Perspectives were sought concurrently from community members, cholera survivors and caregivers, traditional and community leaders, health workers, and public health and humanitarian officials, and interpreted across, rather than within, single levels using the SEF. The inclusion of both urban Lusaka and rural Monze District allowed some comparison across contrasting settings, though this was not a primary analytical objective and the findings in Section 3 are, except where noted, aggregated across sites. The predetermined, protocol-driven sample reduced the risk that any single respondent category was substantially underrepresented and supports comparability with the parallel Burundi arm.

Several limitations should, however, be noted. The study was conducted in selected communities during an active outbreak. Its findings are not statistically generalisable and may not transfer to other districts or to periods further removed from an outbreak. Group settings may have shaped disclosure, particularly regarding stigma and vaccine hesitancy, and social-desirability effects may have shaped responses to a team identifying itself as affiliated with the Ministry of Health and ZNPHI (Section 2.3). Coding was conducted on English-language transcripts of encounters held partly in Nyanja or Tonga, and translation may have introduced some loss of nuance. Socio-demographic detail, such as sex composition, was not consistently recorded, limiting sub-group analysis (Table 1). Site comparisons rest on twice as many encounters in Lusaka as in Monze and are therefore tentative. Recall bias is possible among survivors and caregivers describing a past illness episode. The permanent-residence eligibility criterion (Section 2.4) likely under-represents mobile or recently arrived residents, and the mobility findings rest primarily on key-informant accounts. Because the sample was fixed a priori, additional encounters could not be allocated to topics that proved analytically rich during fieldwork. The population-mobility and gendered household-decision-making findings (Sections 3.2, 3.3) were captured through relatively few coded excerpts and should be treated as indicative rather than well established. Further research with sampling frames designed to reach mobile populations and male household decision-makers would help substantiate them.

## 5. Conclusions

Cholera prevention and control in Zambia, as perceived by the community members, survivors, leaders, and officials in this study, is shaped by the interaction of individual belief, household and community dynamics, environmental conditions, health system experience, and institutional responsiveness. Many participants demonstrated generally accurate biomedical knowledge of cholera, but risk was often not believed until illness was personally experienced. Moralised, blame-laden explanations continue to generate stigma, even though communities correctly identify structural drivers. Preventive action was widely reported as willing but constrained by cost and access. Stigma was described as ongoing in urban Lusaka but as having receded in rural Monze after targeted sensitisation, where absent latrines and imported cases were more prominent. Oral cholera vaccine acceptance was described as common, but the refusal reported by a minority, attributed to personal conviction, religious belief, rumours and campaign fatigue, together with access gaps where campaigns were geographically targeted, calls for differentiated responses. Gendered household dynamics, population mobility-linked transmission, and perceived inequity at the point of care rest on a smaller evidence base within this dataset and warrant more targeted investigation. Reducing transmission and improving timely care-seeking will require more than knowledge-focused messaging. Sustained, trusted, local language sensitisation; equitable distribution of prevention commodities; and continued WASH and waste infrastructure investment are recommended.

## Data Availability

The data underlying this study are qualitative interview and focus group transcripts. They cannot be shared publicly because they contain information that could identify participants and named institution, and participants consented to the use of their data for this study. The study codebook (S1 Appendix) and additional de-identified quotations for each theme (S1 Table) are provided as Supporting Information. De-identified transcripts are available on request (to the corresponding author), for researchers who meet the criteria for access to confidential data and with approval from the ERES Converge Institutional Review Board.

## Acknowledgments

The authors thank the district health teams, community and traditional leaders, and all participants in Lusaka and Monze for their time and contributions.

## Supporting information

**S1 Checklist. COREQ checklist.** Consolidated Criteria for Reporting Qualitative Research checklist completed for this study.

**S1 Appendix. Qualitative codebook.** Coding domains, codes and definitions used in the analysis, with the mapping of codes to themes and subthemes.

**S1 Table. Additional illustrative quotations by theme and subtheme.** De-identified excerpts with data collection ID and study site, including quotations moved from the main text and those supporting comparisons by site and respondent group.

